# Patterns of pharmacological treatment in people with bipolar I disorder: A secondary analysis of BD^2^ Integrated Network data

**DOI:** 10.64898/2026.12.21.26371075

**Authors:** Sara Siddiqi, Jess G. Fiedorowicz, Anastasia K. Yocum, Jennifer L. Phillips, Lauren Bricker, Nicholas Fabiano, Carolyn Prins, Jennifer L. Kruse, Brittany Wolff, Balwinder Singh, Fernando S. Goes, David J. Bond, Marsal Sanches, Osama A. Abulseoud, Jair C. Soares, Giovana B. Zunta-Soares, Kathryn E. Lewandowski, Mark A. Frye, Marco Solmi, the BD² Integrated Network Consortium Members

**Affiliations:** University of Ottawa, Ottawa, ON, Canada; The Ottawa Hospital/Ottawa Hospital Research Institute Ottawa, ON, Canada; Breakthrough Discoveries for thriving with Bipolar Disorder (BD²), Easton, MD 21601, USA; University of Ottawa Institute of Mental Health Research at the Royal, Ottawa, ON, Canada; Department of Psychiatry, University of Michigan, Ann Arbor, Michigan, USA; Jane & Terry Semel Institute for Neuroscience & Human Behavior, University of California, Los Angeles, Los Angeles, CA, USA; Department of Psychiatry and Psychology, Mayo Clinic, Rochester, MN, USA; Department of Psychiatry and Behavioral Sciences, Johns Hopkins University School of Medicine, Baltimore, MD, USA; Louis A. Faillace Department of Psychiatry and Behavioral Sciences, UTHealth McGovern Medical School, Houston, Texas, USA; UTHealth Bipolar Disorder Specialty Unit, Houston, Texas, USA; UTHealth Houston Behavioral Sciences Campus, Houston, Texas, USA; Department of Psychiatry and Psychology, Mayo Clinic Arizona, Phoenix, AZ, United States; Department of Neuroscience, Graduate School of Biomedical Sciences, Mayo Clinic College of Medicine, Phoenix, AZ, United States; University of Texas Health Sciences Center at Houston, Texas, USA; McLean Hospital, Harvard Medical School, Massachusetts, USA; Department of Child and Adolescent Psychiatry, Charité Universitätsmedizin, Berlin, Germany

**Keywords:** Bipolar disorder, Psychotropics, Evidence-based medicine, CANMAT, Network Analysis

## Abstract

**Background:** Medications are foundational treatment for bipolar I disorder (BD-1), and often used in combination. We aimed to summarize psychotropic patterns, identify treatment concordance with practice guidelines and meta-analytic evidence, and assess patterns of co-prescription in the Breakthrough Discoveries for Thriving with Bipolar Disorders (BD^2^) Integrated Network.

**Methods:** This cross-sectional analysis assessed baseline psychotropic prescription across six U.S. sites in the BD^2^ Integrated Network. Descriptive statistics summarized psychotropic use, concordance with Canadian Network for Mood and Anxiety Treatments (CANMAT)/International Society of Bipolar Disorders (ISBD) practice guidelines, and identified participants reporting use of psychotropics with effect size magnitudes for efficacy/weight gain/extra-pyramidal symptoms according to the Evidence-Based Interventions-Bipolar Disorder (EBI-BD) tool. Co-prescription patterns were evaluated using network analysis.

**Results:** Five-hundred-eighty (94%) participants received scheduled psychotropics, and 12% received a monotherapy. Overall, 83%/4%/1% of participants were prescribed at least one CANMAT first-/second-/third-line medication, and 6% had non-CANMAT/ISBD associated profiles. Regarding efficacy, 72%/21%/3% of participants were prescribed at least one medium-to-large/small/very small effect size treatment; and 31% had medium-to-large effect sizes with moderate-to-high evidence certainty. The average number of psychotropics prescribed increased with age (Spearman’s ρ= 0.19, *p*<0.0001), and monotherapies were more common in males (χ²=5.23, *p*=0.02). Co-prescription patterns indicated no clear clustering (overall-network modularity=0.12; male=0.21; female=0.13). Lamotrigine, bupropion, and lithium had the highest strength centrality (overall co-prescribing) in the network.

**Conclusions:** Treatment in BD^2^ reflects general concordance with guidelines, has modest sex differences, and combined pharmacotherapy increased with age. These results may inform learning health network initiatives, and future work on co-occurring conditions.

**HIGHLIGHTS:**

- Most participants in the BD^2^ cohort were treated with at least one CANMAT/ISBD guideline recommended first-line agent
- The number of concurrent psychotropic medications reported increased with age
- Males reported a higher proportion of monotherapies, and females reported a higher average frequency of the number of psychotropics

## INTRODUCTION

Pharmacological therapy is a primary method of treatment for bipolar disorder (BD) (1), and the condition can be complex to manage. As a classically episodic illness with a variable course, assessment of treatment response or non-response requires longitudinal assessment, and consideration of whether the observed course following treatment represents an improvement from the expected course based on the individual’s prior illness history. Practice guidelines, based largely on trial data, are challenging to integrate into care. Complete response to monotherapy is infrequent and patients may have residual symptoms. Treatments also carry considerable side-effect burden requiring consideration of patient preference and values. Incomplete response often leads to combined pharmacotherapy, which becomes the rule rather than the exception (2–4). Clinical trial evidence focuses largely on individual agents alone or as augmentation, therefore there is limited data to guide many of the complex regimens patients end up receiving in real world settings.

The leading practice guidelines for bipolar disorder (5) developed by the Canadian Network for Mood and Anxiety Treatments (CANMAT) and the International Society for Bipolar Disorders (ISBD) were most recently comprehensively developed in 2018 (6) and partially updated in (2023) (7). Guideline development is complicated by the need for an evidence-base addressing acute mood states (e.g., depression, mania) or prevention of episodes given the aforementioned course of illness, as well as BD subtype. CANMAT/ISBD guidelines for BD-1 organize treatments for each phase of illness (e.g., depressive, manic, maintenance) into first-line, second-line, third-line and not recommended therapies for each indication based on quality of evidence for varied efficacy, safety considerations, and expert consensus. Notably, first-line treatments are recommended based on a high quality of evidence and clinical consensus, namely meta-analyses or double blind randomized controlled trials with large sample sizes (6).

Complementing treatment guidelines, as part of the U-REACH project framework (8), available Evidence-Based Interventions for BD (EBI-BD) are summarized in a living umbrella review and communications hub (9). EBI-BD includes a tool for shared-decision making with an open-access platform to appraise the latest evidence across intervention studies for treatment of BD. The database summarizes measures from systematic reviews with pairwise or network meta-analyses of randomized controlled trials that included treatment of BD as an intervention of interest (monotherapy, augmented or combination). The database can be found at: https://ebibd-database.org/. The resultant information can not only guide clinical decisions, but also allow for assessments of estimated efficacy across BD phases, and measures of side-effect risk associated with prescribed medications.

Existing literature has often described medication use based on drug classes (2, 10), the present study links participant medication regimens in a real-world sample to both the guideline concordance and the size and certainty of the meta-analytic evidence regarding the medication(s) used. Understanding medication use in patients with BD could inform clinical practice, and support future research on shared decision making for treatment planning. This descriptive study involved a cross-sectional analysis of medication patterns in patients with BD-1 enrolled in the Breakthrough Discoveries for Thriving with Bipolar Disorders (BD^2^) Integrated Network longitudinal cohort study. The aims of this study were to summarize psychotropic use, examine concordance of treatment with BD-1 CANMAT/ISBD guidelines, determine the proportion of participants taking any medications with medium-to-large meta-analytic evidence for efficacy, proportion of participants with varying evidence magnitudes for weight gain, and extrapyramidal symptoms (EPS) according to the EBI-BD tool; and to summarize co-prescribing patterns of psychotropic use with network analyses.

## METHODS

### Data Source & Eligibility

BD^2^ Integrated Network is a multi-site, prospective, longitudinal cohort study of participants with BD-1 across 11 sites in North America (11). Baseline assessments are conducted to collect information on demographics, medical history, psychometrics, family history, lifestyle factors, neuroimaging, biosample assays/biological assessments, sleep and cognitive function among other assessments. Participants enrolled at the sites were: ages 18-81, had a diagnosis of BD-1 based on a structured clinical interview, and were in a stable enough condition to participate in the study. This study is a secondary data analysis of participants included in the Inaugural Data Release from Wave 1 (Version 1.0, February 2026, n= 615). This includes participants from the following six first-wave sites: Johns Hopkins University, Mass General Brigham-McLean Hospital, Mayo Clinic, University of California Los Angeles, University of Michigan, UTHealth Houston. For this cross-sectional analysis, we restricted our analyses to medications that were reported as standard, scheduled. Furthermore, we focused on psychotropics primarily: mood stabilizers, antipsychotics, antidepressants, stimulants, sedative/hypnotics and other psychotropics prescribed primarily for psychiatric conditions. Participant records of opioids, dopaminergic agonists, and nutraceuticals were excluded. We included participants that reported no scheduled medication for accurate reporting of frequencies. Medication exposure was taken from the adjudicated BD² medication release (Version 1.1, December 2026; described in Supplemental Methods). Descriptive statistics were used to summarize psychotropic use in this sample. This study was conducted in accordance with STROBE (The Strengthening the Reporting of Observational Studies in Epidemiology) guidelines – cross-sectional studies (12).

### Outcomes

Primary outcomes were to: summarize prescribing patterns across sex and age, identify the proportion of participants on CANMAT/ISBD-recommended treatment lines, and identify the proportion of participants prescribed psychotropics with each magnitude of evidence for efficacy, weight gain, EPS, and with evidence certainty according to the EBI-BD tool.

The CANMAT/ISBD guidelines for patients with BD-1 (6, 7) were used to classify all participants as prescribed: first-, second-, or third-line treatments. The key is shown in the Supplemental Data File. In addition, we assessed whether participants were prescribed medication regimens that are not recommended by CANMAT/ISBD. Participants were classified with the highest ranked treatment line present when multiple medications were used (e.g., combination therapy with a first- and third-line treatment would be considered receiving a first-line treatment). As such, for the purposes of this study guideline concordance was defined as reporting of at least one CANMAT/ISBD recommended first-line treatment regardless of the level of evidence for any other medications prescribed. The proportion of participants on each treatment line was determined. Baseline assessment for the Young Mania Rating Scale (YMRS) (12) and Montgomery Åsberg Depression Scale (13) were used to estimate a participant’s current BD phase (cutoffs of 12 and 10 respectively, described in the Supplemental Methods), and treatment line was summarized across BD phase. Phase stratified summaries excluded participants with mixed features.

The EBI-BD tool was used to identify the standardized mean differences (eSMD) from placebo based on meta-analytic evidence for each psychotropic across BD phases and various outcomes (9). For this analysis, the sample excluded participants with no records of scheduled psychotropics from the proportions. The eSMDs for the following outcomes among adults were recorded within each BD phase: symptom change as a measure of efficacy, weight gain and EPS as measures of adverse events. eSMDs were classified based on the strength of magnitude: very small (<0.2), small (0.2 - 0.49), medium (0.5-0.8), and large (>0.8), data extraction is described in the Supplemental Methods. The key is shown the Supplemental Data File. Participants were assigned to the medication with the highest magnitude when multiple medications with meta-analytic evidence were being used. For each outcome, the proportion of participants prescribed medications within each magnitude classification was determined, and the efficacy outcome classification was also completed while considering participant’s current BD phase. The EBI-BD tool includes a measure of evidence certainty for each eSMD(13); *Grading of Recommendations Assessment, Development and Evaluation* (GRADE), these ratings were summarized across each participants’ highest magnitude eSMD for efficacy. A sensitivity analysis was conducted for efficacy summaries restricting the sample to participants with eSMD’s that had a ‘Moderate’ or ‘High’ GRADE rating in the EBI-BD tool. Participants in a mixed phase of BD-1 were excluded from the phase-stratified analysis.

Secondary outcomes were to examine co-prescription patterns for psychotropics with at least 2% prevalence in the sample (based on pre-analysis review of individual medication frequencies to reduce inclusion of psychotropics with very low counts for which patterns could not be reliably inferred), and to assess sex differences across co-prescription patterns.

### Statistical analyses

Descriptive statistics were used to summarize combined pharmacotherapy, and prescription patterns across sex and age. Combined pharmacotherapy or polypharmacotherapy was defined as reporting of two or more standard scheduled psychotropics. An independent samples t-test was conducted to compare the average number of prescribed psychotropics across sex, and a chi-square test was used to compare the proportions of participants reporting a psychotropic monotherapy by sex. A Spearman rank correlation was performed to compare the number of psychotropics across age, and Jonckheere-Terpstra was used to assess whether psychotropic counts increased across age-groups. For the remaining primary outcomes (CANMAT/ISBD and EBI-BD summaries), analyses were purely descriptive.

For co-prescription patterns, similarity matrices were generated using Jaccard coefficients to normalize for individual psychotropics that were highly prevalent (14, 15). A network analysis was created based on the Jaccard matrices summarizing co-prescribing patterns of psychotropic use. The igraph package (16) was used to generate the network using the Fruchterman-Reingold method (17) to determine node placement. Clustering was identified (described in Supplemental Methods) and modularity, a measure of the strength of the generated clusters was assessed (18). A summary of the network analysis including measures such as density, centrality and stability were determined; these measures have previously been used to assess co-prescribing patterns and drug similarity networks in pharmacology (11, 19, 20). In our networks, each node corresponds to a psychotropic, the number of nodes indicates the total number of medications in the network. Edges correspond to medications that are co-prescribed, where thicker edge weights indicate a higher frequency of co-prescription, and network density is the ratio of the number of observed co-prescription connections and the total possible connections (19). Each psychotropic has an associated centrality measure of strength, corresponding to the sum of the weight of each connection (21). Correlation stability (CS) for strength was determined for each network using a case-dropping with bootstrapping approach, and evaluated with a correlation level of 0.7 as recommended by Epskamp and colleagues (21, 22). Other measures summarized are described in the Supplemental Methods. Separate Jaccard coefficient co-prescribing networks were generated across sex to assess network differences using 1000 participant level permutations. A Monte Carlo permutation *p*-value was determined for comparisons of Euclidean distance (a measure of matrix differences) (23, 24), edge weight, strength, and network density across sex, similar methods have previously been applied in the literature for co-prescribing network comparisons (25, 26). Modularity and measures of centrality were determined in the sex-stratified networks.

All analyses were completed in RStudio (R version 4.5.2), results were considered statistically significant when p<0.05. Given the descriptive focus and lack of specific inferential hypotheses for testing, adjustments were not made for multiple comparisons.

### Ethics

The BD^2^ Integrated Network Longitudinal Cohort Study for Deep Phenotyping in Bipolar Disorder was centrally approved (initial approval March 28, 2024, last amendment May 26, 2026) by BRANY IRB (# BD2IN-LCP-100/BRANY File # 23-08-719-Master File (CIRB)), acting as the central IRB. The current analysis was conducted with REB approval also through Clinical Trials Ontario [CTO Project ID: 5350].

## RESULTS

### Summary of prescribing patterns

The inaugural data release included baseline data from n=615 participants from the BD^2^ Integrated Network cohort, and n=580 participants reported use of at least one standard, scheduled psychotropic during the baseline interval (**Figure 1**). Characteristics of participants are shown in **Table 1**, 63% of the sample was female (n=387), the average age of participants was 41.2 (SD = 13.6), and most participants were estimated in a euthymic mood state at their baseline assessment based on symptoms (71%, n=436). Six percent of participants (n=35) were not taking any scheduled psychotropics, 12% received (n=72) a monotherapy, while the remaining participants received a combined pharmacotherapy (23% with two medications, 27% with three, 17% with four, and the remaining 15% with five or more medications. A higher proportion of males were prescribed a monotherapy, compared to females (males: n=36 (16%); females: n=36 (9%); (χ²=5.23, *p*=0.02). The psychotropics with highest prescription frequency were lamotrigine (247/615, 40%) and lithium (192/615, 31%). A complete list of the frequency of psychotropic reporting is indicated in **Supplemental Table 1**. The most reported class of psychotropics were mood stabilizers (72%, n=443), all classes are shown in **Supplemental Table 2**. On average females reported a higher average number of psychotropics compared to males (females: Mean=3.1; SD=1.7; males: Mean=2.7; SD = 1.7; t=2.5, df=613, *p*=0.01). The number of psychotropics prescribed increased across age (Spearman’s ρ = 0.19, *p*<0.0001; age-groups (JT = 87,011, *p*<0.0001), **Supplemental Table 3).**

**Figure 1.**
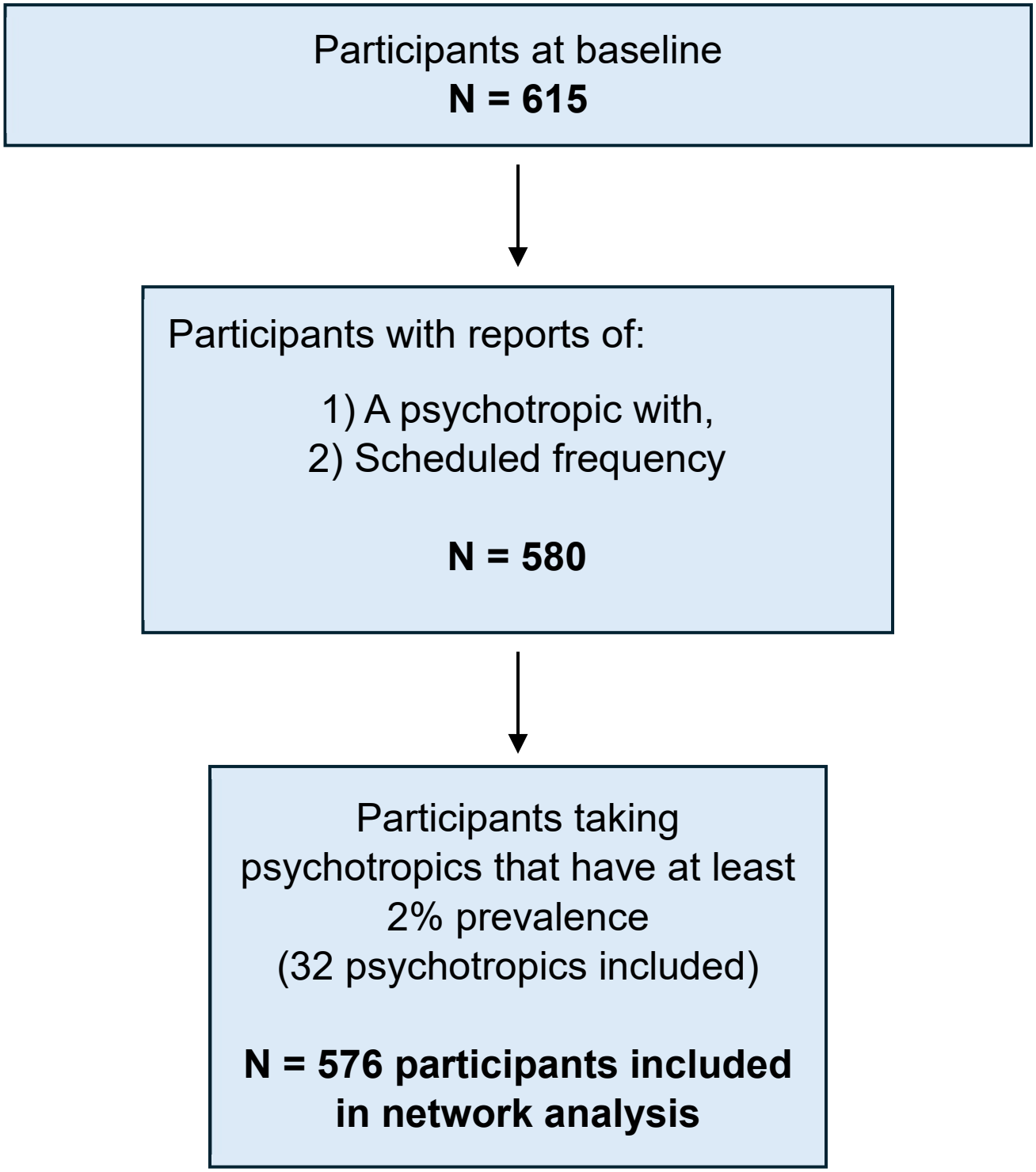
Flowchart of participant inclusion in pharmacological pattern assessments.

**Table 1.** Demographic characteristics of included BD^2^ Integrated Network participants.

| **Demographic Characteristic** | **Overall<br>(n=615)<br>N (%)** | **Female<br>(n=387)<br>N (%)** | **Male<br>(n=228)<br>N (%)** |
|---|---|---|---|
| **Sex** |  |  |  |
| Female | 387 (63) | ------- | ------- |
| Male | 228 (37) | ------- | ------- |
| **Age Category** |  |  |  |
| 18-25 | 76 (12) | 49 (13) | 27 (12) |
| 26-35 | 174 (28) | 117 (30) | 57 (25) |
| 36-45 | 137 (22) | 83 (21) | 54 (24) |
| 46-55 | 122 (20) | 81 (21) | 41 (18) |
| 56-65 | 78 (13) | 44 (11) | 34 (15) |
| >65 | 28 (5) | 13 (3) | 15 (7) |
| **Ethnicity** |  |  |  |
| Hispanic | 62 (10) | 40 (10) | 22 (10) |
| Non-Hispanic | 553 (90) | 347 (90) | 206 (90) |
| **Education** |  |  |  |
| High school or less | 47 (8) | 28 (7) | 19 (8) |
| Part college or graduated 2-year college | 201 (33) | 130 (34) | 71 (31) |
| Graduated 4-year program | 172 (28) | 111 (29) | 61 (27) |
| Part or completed graduate/professional training | 195 (32) | 118 (30) | 77 (34) |
| **Employment** |  |  |  |
| Part-time job | 122 (20) | 83 (21) | 39 (17) |
| Full-time job | 244 (40) | 146 (38) | 98 (43) |
| In school/training | 29 (5) | 18 (5) | 11 (5) |
| Keeping house or care giving | 9 (1) | * | <1 |
| Retired | 32 (5) | 17 (4) | 15 (7) |
| Unemployed | 87 (14) | 48 (12) | 39 (17) |
| Disabled | 92 (15) | 68 (18) | 24 (11) |
| **BD Phase (Derived with YMRS and MADRS)<sup>#</sup>** |  |  |  |
| Depression | 160 (26) | 110 (28) | 50 (22) |
| Euthymic | 436 (71) | 265 (69) | 171 (75) |
| Manic | 9 (1) | * | * |
| Mixed | 10 (2) | * | * |
| **Mean BMI (SD)** | 30.0 (7.2) | 30.5 (8.0) | 29.3 (5.5) |
| **Co-occurring Psychiatric Conditions (Lifetime)\*\*** |  |  |  |
| Alcohol Use Disorder | 302 (51) | 182 (47) | 120 (53) |
| Cannabis Use Disorder | 195 (32) | 120 (31) | 75 (33) |
| Generalized Anxiety Disorder | 175 (28) | 127 (33) | 48 (21) |
| Social Anxiety Disorder | 98 (16) | 64 (17) | 34 (15) |
| Panic Disorder | 83 (13) | 58 (15) | 25 (11) |
| Specific Phobia | 16 (3) | * | * |
| PTSD | 228 (37) | 173 (45) | 55 (24) |
| Other Specific Anxiety Disorder | 35 (6) | 21 (5) | 14 (6) |
| Obsessive Compulsive Disorder | 36 (6) | 28 (7) | 8 (4) |
| Other Specific Trauma Stress Disorder | ≤5 (≤1) | * | * |

<sup>#</sup>YMRS scores 12+ & MADRS scores 10+ were classified in a "mixed" mood state, otherwise YMRS scores 12+ were classified as a "manic" mood state, and MADRS scores 10+ were classified as a "depressive" mood state; remaining participants categorized in a "euthymic" state (See Supplemental Methods)
\*Counts below 5 not shown; \*\*missing data for each condition excluded
BD= Bipolar Disorder, BD<sup>2</sup> = Breakthrough Discoveries for thriving with Bipolar Disorder, MADRS = Montgomery Åsberg Depression Rating Scale ; PTSD = Post-traumatic stress disorder, YMRS = Young Mania Rating Scale

### CANMAT/ISBD

There were n=580 participants (94%) that reported standard, scheduled psychotropic use during the baseline interval. Considering recommendations for any phase of illness for pharmacological records, 83% of participants were prescribed at least one first-line treatment for BD-1, 4% were prescribed at least one second line, and 1% had only a third line treatment in any phase of BD (**Figure 2A**). There were 6% (n=37) of participants with only records of scheduled medications that are not specific to CANMAT/ISBD guidelines, and 6% (n=35) of participants without any scheduled psychotropics. There was n≤5 participants prescribed treatment regimens that are specifically not recommended by CANMAT/ISBD; most of these were participants in a manic phase and prescribed lamotrigine. CANMAT/ISBD treatment line was descriptively similar across sex (females – first line: 83%%, second line: 4%, third line: 2%; males – first line: 84%, second line: 4%, third line: 1%). Treatment line assessed based on current BD mood phase also demonstrated that most participants were prescribed first-line treatments (**Figure 2B**).

**Figure 2.**
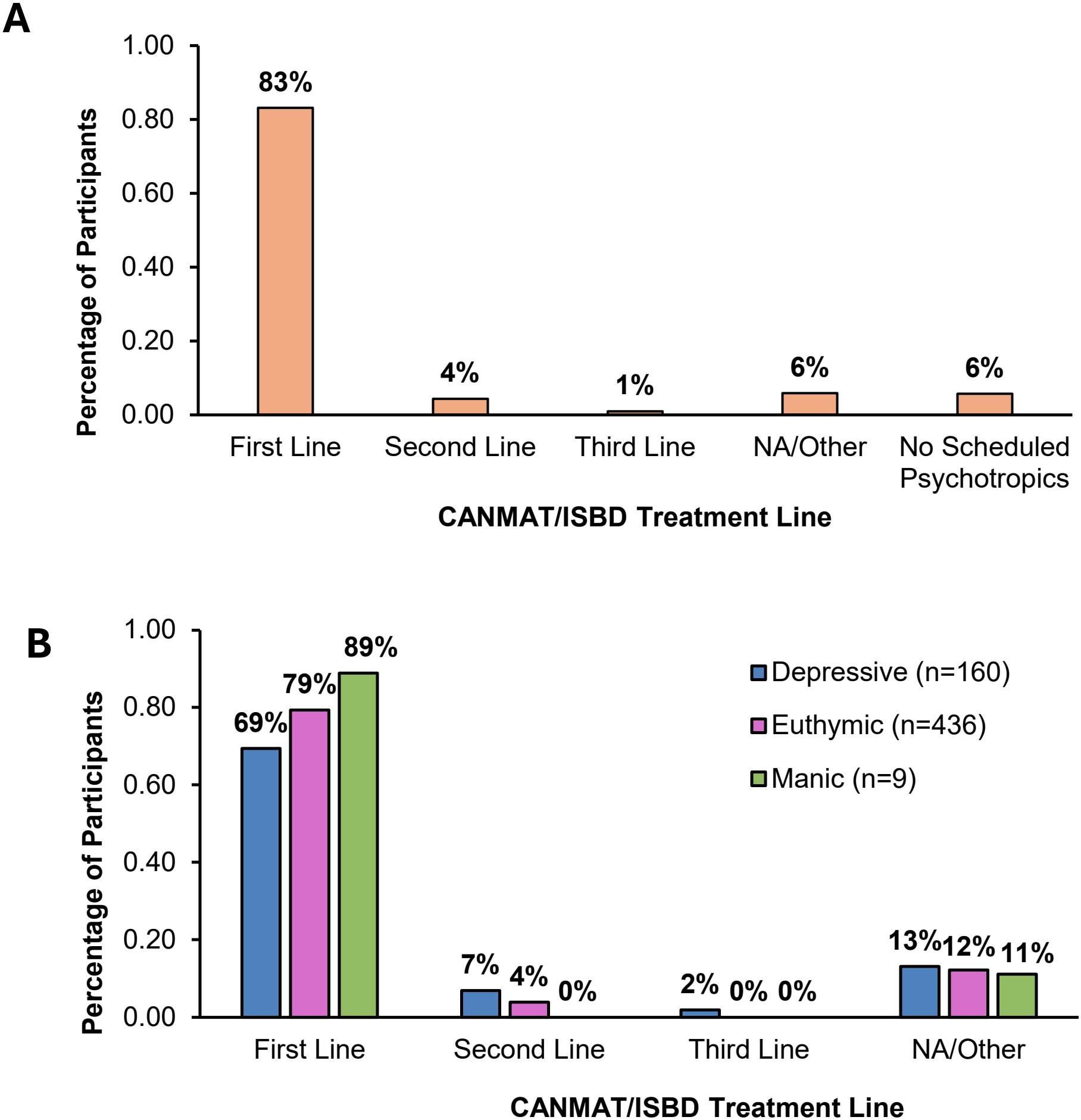
Proportion of participants prescribed psychotropics on each CANMAT treatment line. Highest order treatment line was considered for each participant. A) Overall (n=615), NA/Other – indicates participants not currently prescribed any guideline recommended medication regiment; B) Stratified by current BD phase (n=605), participants without scheduled psychotropics are not shown by phase (n=35), dropped participants in a mixed phase (n=10). BD = Bipolar disorder; CANMAT = Canadian Network for Mood and Anxiety Treatments; NA= Not applicable

### EBI-BD

Most participants were prescribed at least one scheduled psychotropic that had a medium-to-large (≥0.5 eSMD, 72%, n=419/580) magnitude of meta-analytic efficacy estimates regardless of consideration for current BD phase. Within and considering the depressed phase most participants (62%, n=90/146) were prescribed regimens with medium-to-large effect sizes. Within and considering the euthymic phase most participants had medications with small eSMDs for efficacy; very few participants reported a manic phase, as such results are purely descriptive (**Figure 3**). The proportion of participants prescribed scheduled psychotropics with each magnitude of efficacy was similar across sex, as shown descriptively in **Supplemental Figure 1**. Overall, 63% (365/580) of participants were prescribed psychotropics with “low/very low” GRADE ratings for the highest efficacy point estimate across any BD phase (**Supplemental Figure 2**). In a sensitivity analysis limiting the medications to those with “moderate” or “high” GRADE confidence in the eSMD, 31% (n=180/580) of participants were prescribed a psychotropic with a medium-to-large point estimate of efficacy; in any phase of BD. Similarly, within each phase of BD most participants were prescribed psychotropics with small effect sizes when limiting GRADE to moderate or high confidence in the eSMD (**Supplemental Figure 3**). There was only one psychotropic regimen identified as prescribed in the present sample with a large positive eSMD for efficacy in depressive symptom change and a moderate/high GRADE rating from the EBI-BD tool (fluoxetine + adjunct, eSMD=2.15 [95%CI: 1.16-3.14]), as such medium-to-large eSMDs are grouped in description above. Considering the adverse effects, 58% (337/580) and 72% (n=419/580) of participants were prescribed scheduled psychotropics that respectively had a medium-to-large eSMD magnitude for risk of weight gain and risk of EPS (**Supplemental Figure 4).**

**Figure 3.**
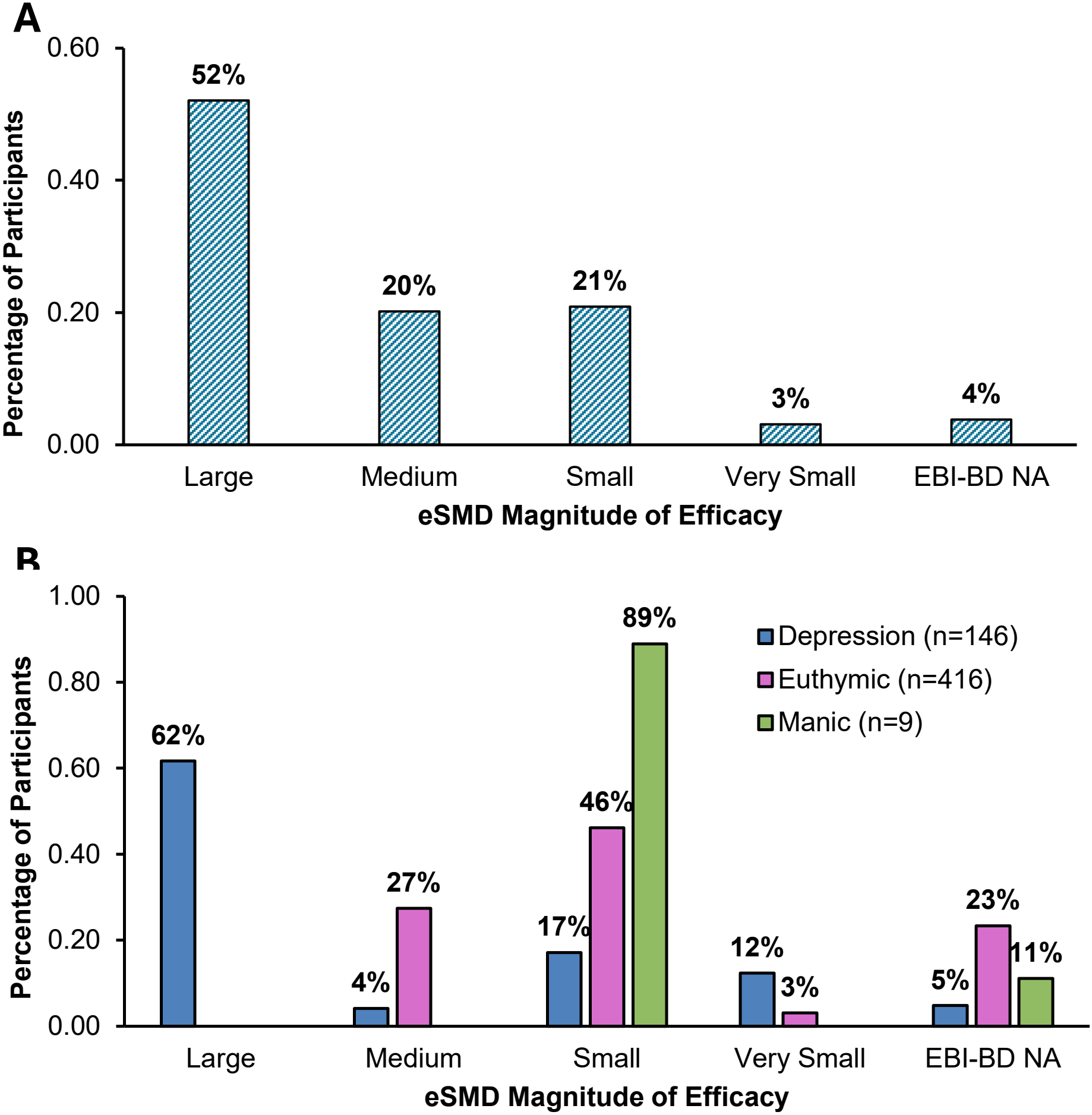
Proportion of participants prescribed psychotropics with varying magnitude of meta-analytic efficacy based on eSMDs. Magnitude defined based on hierarchy in the following order: Large > 0.8*, Medium 0.5-0.8, Small 0.2-0.49, Very Small <0.2, EBI-BD – NA indicates medication that is not available in the tool or a monotherapy with negative point estimates. **A)** Overall (n= 580); **B)** Stratified by current BD phase (n=571), dropped participants in a mixed phase (n=9). BD = Bipolar disorder; EBI-BD = Evidence-based Interventions for Bipolar disorder; eSMD = estimated standardized mean differences NA = Not applicable *Note: Large effect sizes are rare in EBID-BD and low reporting of regimens with large effect sizes does not necessarily indicate poor treatment quality

### Co-prescribing patterns

A subset of n=576 participants were included in the network analysis (**Figure 1**). There were 32 psychotropics summarized through a co-prescription network (**Figure 4**). The overall sample modularity was 0.12 (**Supplemental Table 4**), indicating that partitioning into clusters was not particularly strong according to Newman & Girvan (27). As such, un-clustered network analyses were created. The most commonly co-prescribed medication pairs were: lamotrigine-lithium, bupropion-lamotrigine, lamotrigine-quetiapine, and lithium-quetiapine, each with at least 40 co-prescriptions. Lamotrigine had the highest measure of strength centrality in the overall network analysis, and the strength stability measure of the network was 0.70 (**Figure 4 & Supplemental Table 4**). The measures of strength, betweenness, closeness, and eigenvectors are summarized for all included psychotropics in **Supplemental Table 5**.

**Figure 4.**
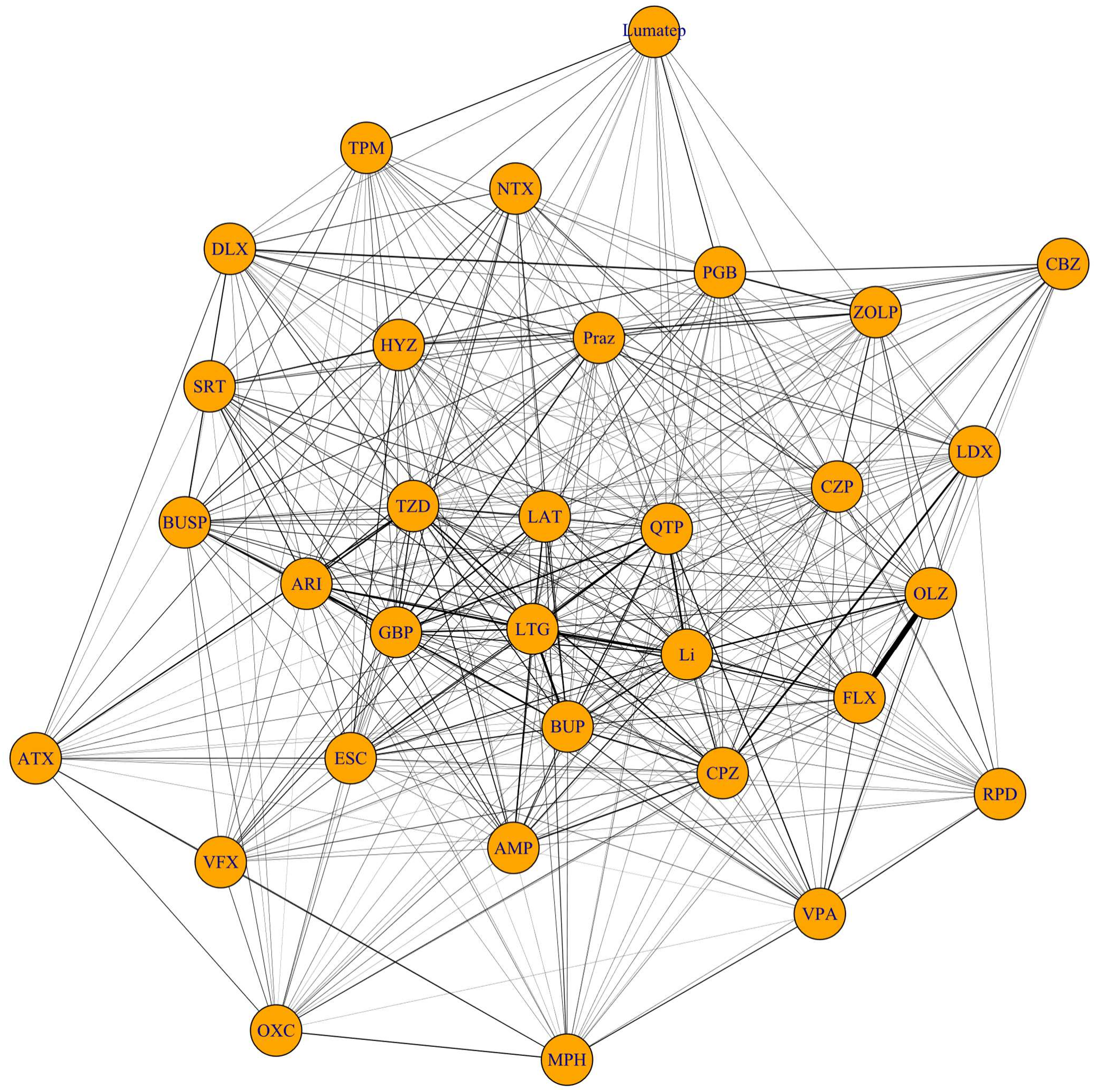
Co-prescribing network of psychotropics in the BD^2^ cohort. Thicker edges correspond to more commonly co-prescribed medications. Ordered by strength centrality: Lamotrigine (LTG), Bupropion (BUP), Lithium (Li), Gabapentin (GBP), Trazodone (TZD), Quetiapine (QTP), Fluoxetine (FLX), Olanzapine (OLZ), Aripiprazole (ARI), Cariprazine (CPZ), Lurasidone (LAT), Prazosin (Praz), Amphetamine mixed salts (AMP), Buspirone (BUSP), Clonazepam (CZP), Pregabalin (PGB), Escitalopram (ESC), Hydroxyzine (HYZ), Lisdexamfetamine (LDX), Sertraline (SRT), Zolpidem (ZOLP), Valproate/divalproex (VPA), Duloxetine (DLX), Naltrexone (NTX), Venlafaxine (VFX), Atomoxetine (ATX), Methylphenidate (MPH), Carbamazepine (CBZ), Topiramate (TPM), Risperidone (RPD), Oxcarbazepine (OXC), Lumateperone (Lumatep).

Sex stratified network analyses are shown in **Supplemental Figure 5**, the modularity score of these was also classified as low (**Supplemental Table 4**), as such un-clustered networks are presented. Lamotrigine had the highest observed strength in the female network (**Supplemental Figure 5**). The measures of strength, betweenness, closeness, and eigenvectors are summarized for all included psychotropics in males in **Supplemental Table 6** and for females in **Supplemental Table 7**. There was a statistically significant difference in the Euclidean distance (matrix difference) of male and female networks (difference=1.52, *p=*0.007). No differences were identified in other measures including density, edge weight and strength (**Supplemental Table 8)**.

## DISCUSSION

Our analysis of baseline data from the BD^2^ Integrated Network revealed that most participants in this cohort were prescribed at least one guideline recommended first-line agent, usually within a regimen of three psychotropics. Living umbrella review analysis similarly indicated high utilization of medications with evidence for efficacy; however, small effect size treatment regimens were more common when moderate-to-high certainty of evidence from the reviews was considered. Some of the treatments with the highest evidence certainty through assessments of GRADE from the living umbrella review often convey smaller effect sizes, following a well-known phenomenon that the optimistic estimates from smaller, earlier phase studies end up attenuated in subsequent larger or more rigorous studies (28). Furthermore, studies with large effect sizes (>0.8) are rare, and often have smaller sample sizes, as such lower reporting of regimens with large effect sizes and moderate-to-high certainty does not indicate poor treatment quality, rather this should be considered in the context of available research, CANMAT/ISBD concordance and management of co-occurring conditions. Network analysis did not reveal any clear clusters or patterns of medication co-prescribing, and the most frequent combinations involved the most commonly prescribed medications, such as lamotrigine. This result may also be encouraging given the relative lack of empirical data to direct choice of one medication combination over another as the clinical trial data focused on adjunctive therapy is focused on the adjunct vs. placebo. Beyond this, incomplete response, residual symptoms, and side-effect management are common in BD and may yield many pairwise combinations rather than a few tight clusters.

There is a consensus that better treatments are needed for BD (29). Incomplete response and breakthrough mood episodes often warrant combined pharmacotherapy, this was a prescribing pattern that was common in this study, which can increase risk for adverse effects and in turn adversely impact adherence (1). Our results support learning health network initiatives of metabolic monitoring and review of regimens that add agents without guideline support. Furthermore, our findings simultaneously underscore a need to develop more effective treatments and to better understand how to most effectively prescribe combination therapies. The latter presents a challenge for clinical trial design, although some designs, such as 2x2 factorial studies can assess the effects of medications alone and in combination and make estimates of whether the combination shows any evidence (or lack) of synergy. Such designs however may be limited by ethical and practical frameworks. Given this and feasibility issues (e.g., cost), observational data may fill a needed gap in the literature.

The largely guideline adherent patterns of prescribing observed in this sample deviates from several published studies from more general population samples. A large UK sample from 2000-2022 found only 18.5% received lithium in their first year following diagnosis with only 4% initiated on it (10). A survey of the international Global Bipolar Cohort (GBC) collaborative network, a federation of research cohorts including over 10K individuals revealed lithium use in 29% of patients (slightly higher in men), 18% were not on any psychotropic medication and 32% were on two or more medications (2), compared to our sample with 6% not on any psychotropic medication, and 83% on two or more medications. Of note, in spite of limited evidence for use in BD, gabapentin use was common (11%), and even prescribed as monotherapy in our analysis. Notably, 28% of the sample reported a co-occurring generalized anxiety disorder, and gabapentin has previously been reported with higher frequency in a population with co-occurring BD and anxiety disorder(30). Globally published estimates of lithium, considered by many a gold-standard and easily indexable for comparisons across studies, vary widely with North American estimates falling between 17-27% (31). U.S. Data from the National Ambulatory Medical Care Survey showed a decline in use from 30 to 18% between 1997 and 2016 (32). Observed lithium use in the current sample (31%) exceeds that expected from the more contemporary US estimates and our polypharmacotherapy rate of 83% greatly exceeds that observed in the GBC, and presumably reflects a combination of distinct populations, referral patterns, and/or prescribing practices of the tertiary sites included. Definitions of polypharmacotherapy also vary across studies. In addition, we show that 83% of participants reported taking medications that are concordant with first-line guidelines, and this may indeed be indicative of specialty care of BD provided at the sites included in analysis.

We identified modest sex differences, as males were prescribed more monotherapies, fewer psychotropics, and had an overall different co-prescribing pattern as assessed by Euclidean distance. These differences may be attributable to different profiles of comorbidities, or co-occurring conditions across sex, and/or female-specific reproductive considerations in prescribing (33). Importantly, in the current sample some co-occurring conditions were more common in females (e.g., PTSD, generalized anxiety disorder), and this could contribute to combined pharmacotherapy. In an analysis of Medical Expenditure Panel Surveys of psychotropics, females were shown to have higher rates of antidepressants, benzodiazepines and antipsychotic use compared to males (34). Furthermore, similar results have been observed in the Swedish National Quality Assurance Register for bipolar disorder, such that females had higher odds of treatment with lamotrigine, benzodiazepines, and antidepressants, while males only had a higher odds of treatment with lithium (33). Gender psychopharmacology considers differences across sex and gender in understanding medication mechanisms of action, response, and efficacy(35), future work should consider these aspects in-addition to prescribing patterns to better characterize treatment profiles.

There are some important limitations to consider in our analyses. First, this sample includes data from specialty-care centers, thereby, limiting generalizability, and medication data are based on a baseline interval and may not be indicative of changes within that period. In addition, participants had to be stable enough to participate, and as such this may exclude more severe cases of BD-1. Our assessments of mood state were inferred from clinical rating scales and do not consider recent course of illness. Current medications might be in part a residual of this past course of illness. Our analyses further did not consider adherence or past treatment response, lack thereof, number of previous episodes, or impact of comorbidities and/or co-occurring conditions. Beyond this, we did not capture the non-pharmacological treatments a participant may be receiving, which may indirectly influence efficacy and prescribing patterns (36). Concordance with guidelines may further not necessarily reflect best practice, and patients who were refractory to first-line treatments would appropriately be considered for second-line treatments, etc. Other limitations in our CANMAT/ISBD concordance analysis include a lack of available data to consider dose of psychotropics (e.g., paliperidone and quetiapine where dose specific guidelines exist), and route of administration (e.g., risperidone and aripiprazole where guidelines differ for long-acting injectables), as such our analysis may over-estimate concordance. The EBI-BD tool offers data on augmentation, for the purposes of our analyses, we considered any treatment regimen with the psychotropic of interest, as isolating the specific combination pairs from the literature that are prescribed in the underlying data was not feasible. Nonetheless, important strengths include a real-world assessment of medication patterns in a well characterized sample, diagnosis of BD-1 confirmed with semi-structured interview from a centralized coordinating center, consideration of sex, and review of evidence of certainty in meta-analytic evidence.

## CONCLUSION

Our analysis provides an initial overview of prescribing patterns within the BD^2^ Integrated Network cohort. Our sample identifies that most participants reported taking at least one guideline recommended first-line agent, and most participants reported a combined pharmacotherapy. Co-prescribing patterns largely reflected frequency, reflecting real-world data and the lack of direction from guidelines and current trial data to direct more complex regimens. Future research is needed to better inform clinicians on the care of people living with this complex illness, and the complex treatment regimens often needed to address its consequences.

## Data Availability

Data used in the preparation of this article were obtained from the BD^2^ Integrated Network study (Dataset Version: V1.0) sponsored by Breakthrough Discoveries for thriving with Bipolar Disorder (BD^2^; https://ror.org/00z5dw933). To access the data, researchers must register for the BD^2^ Data Platform at https://bd2datarelease.indocpilot.io/.

## FUNDING

This work was funded by Breakthrough Discoveries for thriving with Bipolar Disorder (BD²) and Brain Canada.

## ACKNOWLEDGEMENTS & DISCLOSURES

Data used in the preparation of this article were obtained from the BD² Integrated Network study (Dataset Version: V1.0) sponsored by Breakthrough Discoveries for thriving with Bipolar Disorder (BD²; https://ror.org/00z5dw933). To access the data, researchers must register for the BD² Data Platform at https://bd2datarelease.indocpilot.io/. The authors acknowledge the efforts of the BD² Integrated Network Consortium members. The full list of current BD² Integrated Network Consortium members is available here: https://doi.org/10.5281/zenodo.21708193. For up-to-date information on the BD² Integrated Network study, visit bipolardiscoveries.org.

BS reports research grant support from Mayo Clinic, the National Network of Depression Centers, and Breakthrough Discoveries for Thriving with Bipolar Disorder (BD2). He is a KL2 Mentored Career Development Program scholar, supported by CTSA Grant Number KL2 TR002379 from the National Center for Advancing Translational Science (NCATS).

DJB reports receiving lecture honoraria from Aspire Health Partners, the Mayo Clinic, Oklahoma Department of Mental Health and Substance Abuse, University of Minnesota Center for Practice Transformation, University of Vermont, and University of Washington.

JCS is a consultant for Alkermes, has grants from Compass Pathways, MindMed, Relmada, Sunovion, and reports DSMB participation for WCG.

MAF has grant support from Assurex Health, Baszucki Group, Breakthrough Discoveries for Thriving with Bipolar Disorder (BD2), Mayo Foundation, reports CME/travel/honoraria or consulting for Carnot Laboratories, American Physician Institute, and has financial interest/stock ownership/royalties for Chymia LLC MS has received honoraria/has been a consultant for AbbVie, Angelini, Bausch Health, Boehringer Ingelheim, Pharmascience, Lundbeck, Otsuka, Teva. Marco Solmi holds shares of MESAS, S2M.

All other authors have no relevant disclosures to report.

## AI Use Declaration

During the preparation of this work the authors used Claude to assist with code writing in generation of the network analyses. After using this tool, the authors adapted, reviewed and edited the content, and take full responsibility for the content of the published work.

## Notes

### Author Declarations

The BD2 Integrated Network Longitudinal Cohort Study for Deep Phenotyping in Bipolar Disorder was centrally approved by BRANY IRB acting as the central IRB. Clinical Trials Ontario also gave ethical approval for this work.

