## Supplemental for "Patterns of pharmacological treatment in people with bipolar I disorder: A secondary analysis of BD^2^ Integrated Network data"

Affiliations:

#Authors contributed equally
***Corresponding Author:** Sara Siddiqi, MSc. **Address:** The Ottawa Hospital, General Campus, 501 Smyth Road, Ottawa, ON K1H 8L6, Canada. **Email:** ssidd089@uottawa.ca

### SUPPLEMENTAL MATERIALS


1. **Supplemental Methods**
2. **Supplemental Table 1.** Frequency of included scheduled psychotropics
3. **Supplemental Table 2.** Summary of participants with each psychotropic classes
4. **Supplemental Table 3.** Average number of psychotropics across age groups
5. **Supplemental Table 4.** Summary of co-prescribing pattern network analyses overall and across sex
6. **Supplemental Table 5.** Measures of centrality for the overall Jaccard matrix network analysis, ordered by strength.
7. **Supplemental Table 6.** Measures of centrality for the male Jaccard matrix network analysis, ordered by strength
8. **Supplemental Table 7.** Measures of centrality for the female Jaccard matrix network analysis, ordered by strength.
9. **Table 8.** Summary of sex differences across network analyses
10. **Supplemental Figure 1.** Proportion of participants prescribed psychotropics with varying magnitude of meta-analytic efficacy based on eSMDs, across sex
11. **Supplemental Figure 2.** Proportion of participants with each GRADE rating for highest magnitude eSMD prescribed across any phase.
12. **Supplemental Figure 3.** Proportion of participants prescribed psychotropics with varying magnitude of meta-analytic efficacy based on eSMDs with high or moderate GRADE ratings.
13. **Supplemental Figure 4.** Proportion of participants prescribed psychotropics with varying magnitude of meta-analytic based on eSMDs for all participants
14. **Supplemental Figure 5**. Co-prescribing network of psychotropics in the $BD^2$ cohort.
15. **Supplemental References**

### SUPPLEMENTAL METHODS

**Adjudicated Medication Records:** Exposure was defined over each participant’s baseline interval, from the Structured Clinical Interview for DSM-5 (SCID-5) visit to the neurocognitive visit, using date-corrected concomitant medication records. Flagged discrepancies between these records and the SCID-5 medication free text underwent manual, medication-level adjudication, with the concomitant medication record taken as primary when adequate. Lithium exposure also drew on serum lithium levels. The review was triggered by screening for discrepancies and was not an exhaustive re-review of every record. The adjudication was completed after a data cleaning as described in (https://doi.org/10.5281/zenodo.24961518) (1), and then the definition of included psychotropic was manually modified in the present analysis as per our inclusion criteria in Methods, a full list of included and reported psychotropics is shown in Supplemental Table 1.

**BD Phase:** Participants with a combination of YMRS scores over 12 and MADRS scores over 10 were classified in a "mixed" mood state, otherwise YMRS scores over 12 were classified as a "manic" mood state (2), and MADRS scores over 10 were classified as a "depressive" mood state (3) (4); all other participants were categorized as being in a "euthymic" state for application of maintenance phase treatment guidelines.

**EBI-BD Data Extraction:** EBI-BD measures were recorded for adults with eSMDs comparing each psychoactive drug to a placebo, and the medication as an adjunct compared to placebo with an adjunct. For the efficacy outcome, only psychotropics with positive eSMD point estimates (i.e., descriptively more effective than placebo) were included. Meanwhile for the adverse effect outcomes, only psychotropics with negative eSMD point estimates (i.e., descriptively more adverse effects than placebo) were included.

#### Network Analysis:

**Clustering:** Clustering was identified with Louvain community detection across 1000 iterations (5, 6), and consensus clustering (7) with a tau cut-off of 0.5 used to retain clusters present in 50% of the iterations, as has been recommended (8).

**Other Measures Summarized:** Normalized betweenness centrality (co-prescription between other co-prescribed psychotropics) (9), normalized closeness centrality (measure of distance to other psychotropics) (9), normalized eigenvector centrality (measure of psychotropic importance in network) (9), and an assortativity coefficient (measure of similar/dissimilar connections) (10, 11).

**Supplemental Table 1.** Frequency of included scheduled psychotropics

| Scheduled Psychotropic | N | Percent (n=615) | | Scheduled Psychotropic | N | Percent (n=615) |
|---|---|---|---|---|---|---|
| lamotrigine | 247 | 40 | | lorazepam | 9 | 1 |
| lithium | 192 | 31 | | brexpiprazole | 8 | 1 |
| bupropion | 120 | 20 | | citalopram | 8 | 1 |
| quetiapine | 115 | 19 | | clonidine | 8 | 1 |
| aripiprazole | 95 | 15 | | modafinil | 8 | 1 |
| gabapentin | 68 | 11 | | mirtazapine | 7 | 1 |
| trazodone | 59 | 10 | | nortriptyline | 7 | 1 |
| fluoxetine | 58 | 9 | | vortioxetine | 7 | 1 |
| valproate divalproex | 58 | 9 | | clozapine | 6 | 1 |
| lurasidone | 56 | 9 | | guanfacine | 6 | 1 |
| olanzapine | 54 | 9 | | haloperidol | 6 | 1 |
| amphetamine mixed salts | 48 | 8 | | suvorexant | 6 | 1 |
| cariprazine | 40 | 7 | | temazepam | 6 | 1 |
| sertraline | 40 | 7 | | dexmethylphenidate | ≤5 | 1 |
| escitalopram | 37 | 6 | | doxepin | ≤5 | 1 |
| buspirone | 30 | 5 | | eszopiclone | ≤5 | 1 |
| clonazepam | 27 | 4 | | vilazodone | ≤5 | 1 |
| venlafaxine | 27 | 4 | | fluvoxamine | ≤5 | <1 |
| risperidone | 25 | 4 | | asenapine | ≤5 | <1 |
| hydroxyzine | 23 | 4 | | loxapine | ≤5 | <1 |
| duloxetine | 22 | 4 | | paroxetine | ≤5 | <1 |
| lisdexamfetamine | 22 | 4 | | tranylcypromine | ≤5 | <1 |
| oxcarbazepine | 22 | 4 | | armodafinil | ≤5 | <1 |
| prazosin | 22 | 4 | | daridorexant | ≤5 | <1 |
| methylphenidate | 19 | 3 | | diazepam | ≤5 | <1 |
| atomoxetine | 18 | 3 | | disulfiram | ≤5 | <1 |
| pregabalin | 17 | 3 | | imipramine | ≤5 | <1 |
| naltrexone | 16 | 3 | | phentermine | ≤5 | <1 |
| topiramate | 15 | 2 | | | | |
| carbamazepine | 13 | 2 | | | | |
| lumateperone | 13 | 2 | | | | |
| zolpidem | 13 | 2 | | | | |
| ketamine/esketamine | 12 | 2 | | | | |
| desvenlafaxine | 11 | 2 | | | | |
| paliperidone | 11 | 2 | | | | |
| ziprasidone | 11 | 2 | | | | |
| alprazolam | 10 | 2 | | | | |
| amitriptyline | 9 | 1 | | | | |

**Supplemental Table 2. Summary of participants with each psychotropic classes**

| Therapeutic Class | n | Percent (n=615) |
| --- | --- | --- |
| Mood stabilizer | 443 | 72 |
| Antipsychotic | 386 | 63 |
| Antidepressant | 336 | 55 |
| Stimulant | 100 | 16 |
| Sedative/hypnotic | 70 | 11 |
| Substance use treatment | 17 | 3 |
| Other psychotropic | 159 | 26 |

**Supplemental Table 3.** Average number of psychotropics across age groups

| Age | Average Number of Psychotropics | SD | N |
| --- | --- | --- | --- |
| 18-25 | 2.14 | 1.57 | 76 |
| 26-35 | 2.86 | 1.87 | 174 |
| 36-45 | 3.13 | 1.51 | 137 |
| 46-55 | 3.25 | 1.62 | 122 |
| 56-65 | 3.15 | 1.53 | 78 |
| >65 | 3.21 | 1.29 | 28 |

**Supplemental Table 4.** Summary of co-prescribing pattern network analyses overall and across sex

| **Summary of Network Analyses** | | | |
|---|---|---|---|
| **Measure** | **Overall** | **Male** | **Female** |
| **Number of Nodes** | 32 | 32 | 32 |
| **Number of Edges** | 399 | 270 | 361 |
| **Density** | 0.80 | 0.54 | 0.73 |
| **Average Degree** | 24.94 | 16.88 | 22.56 |
| **Assortativity Coefficient** | -0.16 | -0.23 | -0.18 |
| **Edge Weight Range** | 0.003 - 0.44 | 0.01 - 0.59 | 0.006 - 0.33 |
| **Modularity** | 0.12 | 0.21 | 0.13 |
| **Correlation Stability - Strength** | 0.70 | 0.30 | 0.60 |
| **Global Clustering Coefficient** | 0.83 | 0.66 | 0.78 |

**Supplemental Table 5.** Measures of centrality for the overall Jaccard matrix network analysis, ordered by strength.

| Drug | Degree | Strength | Betweenness | Closeness | Eigenvector |
| --- | --- | --- | --- | --- | --- |
| lamotrigine | 31 | 1.89 | 0.04 | 0.05 | 1.00 |
| bupropion | 31 | 1.69 | 0.05 | 0.05 | 0.89 |
| lithium | 31 | 1.64 | 0.05 | 0.05 | 0.88 |
| gabapentin | 28 | 1.59 | 0.08 | 0.05 | 0.82 |
| trazodone | 30 | 1.54 | 0.07 | 0.05 | 0.74 |
| quetiapine | 31 | 1.41 | 0.03 | 0.05 | 0.75 |
| fluoxetine | 27 | 1.40 | 0.01 | 0.04 | 0.75 |
| olanzapine | 27 | 1.39 | 0.04 | 0.04 | 0.74 |
| aripiprazole | 31 | 1.35 | 0.02 | 0.05 | 0.70 |
| cariprazine | 26 | 1.26 | 0.07 | 0.04 | 0.64 |
| lurasidone | 30 | 1.22 | 0.04 | 0.04 | 0.60 |
| prazosin | 25 | 1.15 | 0.03 | 0.04 | 0.55 |
| amphetamine mixed salts | 27 | 1.11 | 0.01 | 0.04 | 0.60 |
| buspirone | 26 | 1.10 | 0.02 | 0.04 | 0.54 |
| clonazepam | 26 | 1.09 | 0.03 | 0.04 | 0.50 |
| pregabalin | 25 | 1.04 | 0.05 | 0.04 | 0.42 |
| escitalopram | 26 | 0.98 | 0.00 | 0.04 | 0.51 |
| hydroxyzine | 23 | 0.95 | 0.02 | 0.04 | 0.44 |
| lisdexamfetamine | 27 | 0.90 | 0.01 | 0.04 | 0.43 |
| sertraline | 23 | 0.88 | 0.01 | 0.04 | 0.44 |
| zolpidem | 23 | 0.87 | 0.03 | 0.04 | 0.39 |
| valproate/divalproex | 23 | 0.86 | 0.03 | 0.04 | 0.44 |
| duloxetine | 22 | 0.85 | 0.02 | 0.04 | 0.38 |
| naltrexone | 19 | 0.77 | 0.00 | 0.04 | 0.40 |
| venlafaxine | 20 | 0.69 | 0.00 | 0.03 | 0.34 |
| atomoxetine | 20 | 0.68 | 0.02 | 0.04 | 0.31 |
| methylphenidate | 21 | 0.66 | 0.01 | 0.03 | 0.29 |
| carbamazepine | 18 | 0.65 | 0.00 | 0.03 | 0.30 |
| topiramate | 21 | 0.64 | 0.01 | 0.03 | 0.29 |
| risperidone | 22 | 0.63 | 0.00 | 0.03 | 0.30 |
| oxcarbazepine | 21 | 0.63 | 0.00 | 0.03 | 0.30 |
| lumateperone | 17 | 0.53 | 0.00 | 0.03 | 0.25 |

**Supplemental Table 6.** Measures of centrality for the male Jaccard matrix network analysis, ordered by strength.

| Drug | Degree | Strength | Betweenness | Closeness | Eigenvector |
| --- | --- | --- | --- | --- | --- |
| lamotrigine | 30 | 1.84 | 0.05 | 0.06 | 0.97 |
| olanzapine | 23 | 1.66 | 0.05 | 0.05 | 1.00 |
| cariprazine | 21 | 1.65 | 0.12 | 0.06 | 0.84 |
| lithium | 30 | 1.60 | 0.02 | 0.05 | 0.87 |
| pregabalin | 20 | 1.59 | 0.06 | 0.05 | 0.81 |
| fluoxetine | 22 | 1.59 | 0.02 | 0.05 | 0.96 |
| bupropion | 27 | 1.47 | 0.02 | 0.05 | 0.79 |
| aripiprazole | 26 | 1.44 | 0.08 | 0.06 | 0.70 |
| zolpidem | 15 | 1.41 | 0.08 | 0.05 | 0.79 |
| gabapentin | 22 | 1.40 | 0.02 | 0.05 | 0.71 |
| quetiapine | 24 | 1.33 | 0.03 | 0.05 | 0.70 |
| clonazepam | 21 | 1.26 | 0.03 | 0.05 | 0.68 |
| trazodone | 21 | 1.25 | 0.04 | 0.05 | 0.60 |
| lisdexamfetamine | 15 | 1.19 | 0.09 | 0.06 | 0.71 |
| prazosin | 13 | 1.14 | 0.05 | 0.05 | 0.58 |
| escitalopram | 20 | 1.13 | 0.05 | 0.05 | 0.55 |
| carbamazepine | 14 | 1.05 | 0.02 | 0.05 | 0.60 |
| lurasidone | 18 | 1.03 | 0.03 | 0.05 | 0.51 |
| valproate/divalproex | 16 | 0.96 | 0.06 | 0.05 | 0.54 |
| sertraline | 13 | 0.86 | 0.02 | 0.05 | 0.41 |
| hydroxyzine | 12 | 0.81 | 0.04 | 0.05 | 0.31 |
| naltrexone | 12 | 0.75 | 0.03 | 0.04 | 0.40 |
| amphetamine mixed salts | 14 | 0.75 | 0.01 | 0.05 | 0.37 |
| duloxetine | 11 | 0.71 | 0.02 | 0.04 | 0.34 |
| risperidone | 12 | 0.64 | 0.04 | 0.04 | 0.25 |
| methylphenidate | 14 | 0.61 | 0.00 | 0.04 | 0.33 |
| venlafaxine | 10 | 0.56 | 0.00 | 0.04 | 0.29 |
| oxcarbazepine | 12 | 0.56 | 0.00 | 0.04 | 0.31 |
| buspirone | 11 | 0.54 | 0.00 | 0.04 | 0.27 |
| atomoxetine | 8 | 0.50 | 0.01 | 0.04 | 0.18 |
| lumateperone | 10 | 0.38 | 0.00 | 0.04 | 0.24 |
| topiramate | 3 | 0.19 | 0.00 | 0.04 | 0.06 |

**Supplemental Table 7.** Measures of centrality for the female Jaccard matrix network analysis, ordered by strength.

| Drug | Degree | Strength | Betweenness | Closeness | Eigenvector |
| --- | --- | --- | --- | --- | --- |
| lamotrigine | 31 | 1.90 | 0.04 | 0.05 | 1.00 |
| bupropion | 30 | 1.80 | 0.06 | 0.05 | 0.96 |
| gabapentin | 27 | 1.70 | 0.08 | 0.06 | 0.86 |
| lithium | 31 | 1.66 | 0.03 | 0.05 | 0.88 |
| trazodone | 30 | 1.64 | 0.09 | 0.05 | 0.79 |
| quetiapine | 31 | 1.45 | 0.02 | 0.05 | 0.76 |
| buspirone | 26 | 1.32 | 0.07 | 0.05 | 0.64 |
| aripiprazole | 28 | 1.32 | 0.02 | 0.05 | 0.70 |
| lurasidone | 29 | 1.31 | 0.05 | 0.05 | 0.64 |
| amphetamine mixed salts | 27 | 1.27 | 0.01 | 0.04 | 0.67 |
| fluoxetine | 23 | 1.24 | 0.02 | 0.04 | 0.64 |
| prazosin | 24 | 1.23 | 0.02 | 0.05 | 0.62 |
| olanzapine | 23 | 1.18 | 0.03 | 0.04 | 0.59 |
| cariprazine | 22 | 1.07 | 0.04 | 0.05 | 0.57 |
| hydroxyzine | 23 | 1.05 | 0.04 | 0.04 | 0.48 |
| clonazepam | 23 | 0.98 | 0.02 | 0.04 | 0.44 |
| duloxetine | 20 | 0.94 | 0.03 | 0.04 | 0.43 |
| sertraline | 22 | 0.91 | 0.00 | 0.04 | 0.46 |
| escitalopram | 20 | 0.90 | 0.02 | 0.04 | 0.48 |
| pregabalin | 19 | 0.83 | 0.03 | 0.04 | 0.33 |
| topiramate | 19 | 0.80 | 0.01 | 0.04 | 0.37 |
| valproate/divalproex | 21 | 0.79 | 0.01 | 0.04 | 0.37 |
| venlafaxine | 19 | 0.77 | 0.00 | 0.04 | 0.37 |
| naltrexone | 17 | 0.77 | 0.01 | 0.04 | 0.38 |
| atomoxetine | 19 | 0.76 | 0.03 | 0.04 | 0.35 |
| lisdexamfetamine | 22 | 0.74 | 0.01 | 0.03 | 0.34 |
| zolpidem | 18 | 0.70 | 0.02 | 0.04 | 0.33 |
| risperidone | 17 | 0.66 | 0.01 | 0.03 | 0.31 |
| methylphenidate | 16 | 0.66 | 0.02 | 0.03 | 0.28 |
| oxcarbazepine | 18 | 0.62 | 0.00 | 0.03 | 0.29 |
| lumateperone | 13 | 0.58 | 0.01 | 0.03 | 0.25 |
| carbamazepine | 14 | 0.46 | 0.00 | 0.03 | 0.22 |

**Table 8.** Summary of sex differences across network analyses

| **Metric** | **Male** | **Female** | **Observed Difference (Males vs Females)** | **p-value** |
| --- | --- | --- | --- | --- |
| **Euclidean distance** | NA | NA | 1.52 | **0.007** |
| **Average Edge weight** | 0.06 | 0.05 | 0.02 | 0.07 |
| **Average Strength** | 1.06 | 1.06 | -0.004 | 0.95 |
| **Density** | 0.54 | 0.73 | -0.18 | 0.25 |

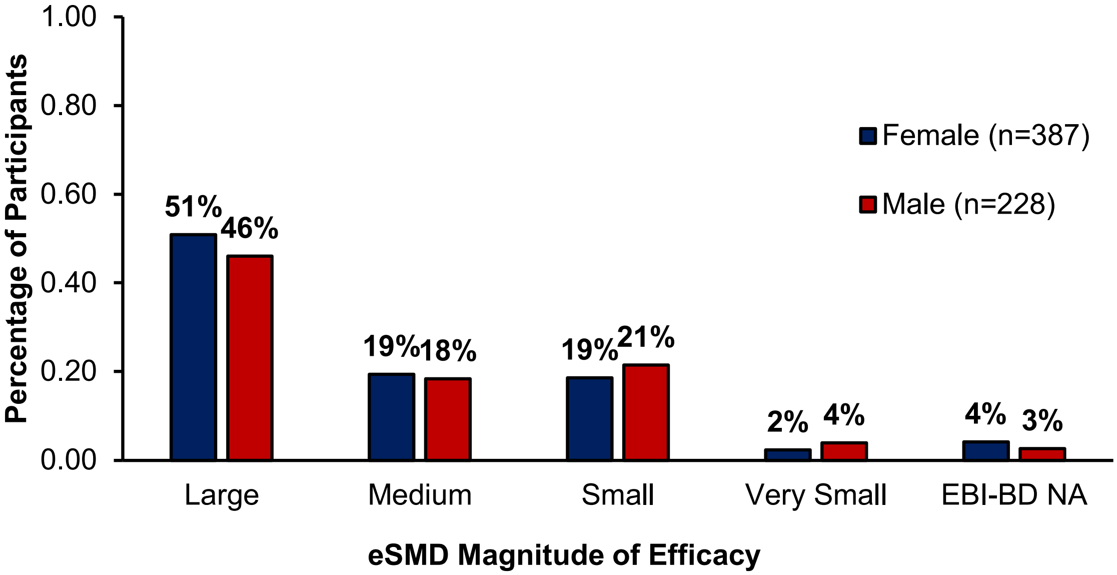



**Supplemental Figure 1.** Proportion of participants prescribed psychotropics with varying magnitude of meta-analytic efficacy based on eSMDs, across sex (overall n=580). Magnitude defined based on hierarchy in the following order: Large > 0.8*, Medium 0.5-0.8, Small 0.2-0.49, Very Small <0.2, EBI-BD – NA indicates medication that is not available in the tool or a monotherapy with negative point estimates.

EBI-BD = Evidence-Based Interventions for Bipolar Disorder; eSMD = estimated standardized mean differences; NA = not applicable

*Note: Large effect sizes are rare in EBID-BD and low reporting of regimens with large effect sizes does not necessarily indicate poor treatment quality

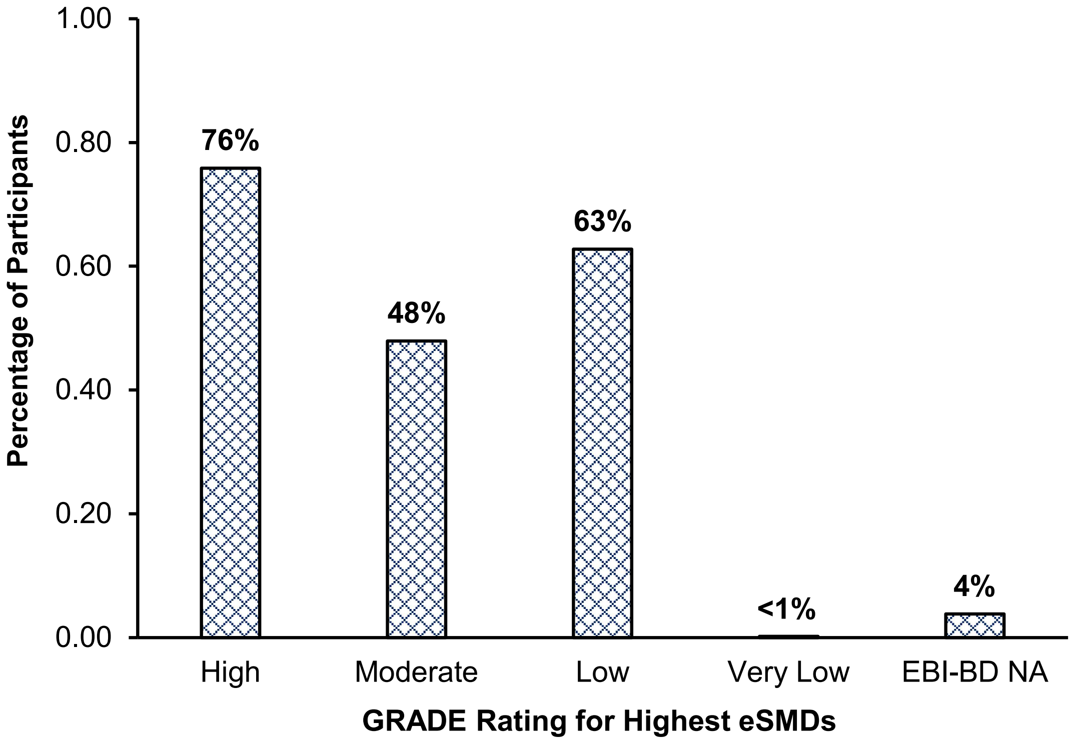


**Supplemental Figure 2.** Proportion of participants with each GRADE rating for highest magnitude eSMD prescribed across any phase. Note: proportions are within each GRADE rating individually (overall n=580), and proportions do not sum.

eSMD = estimated standardized mean differences, GRADE = Grading of Recommendations Assessment, Development and Evaluation

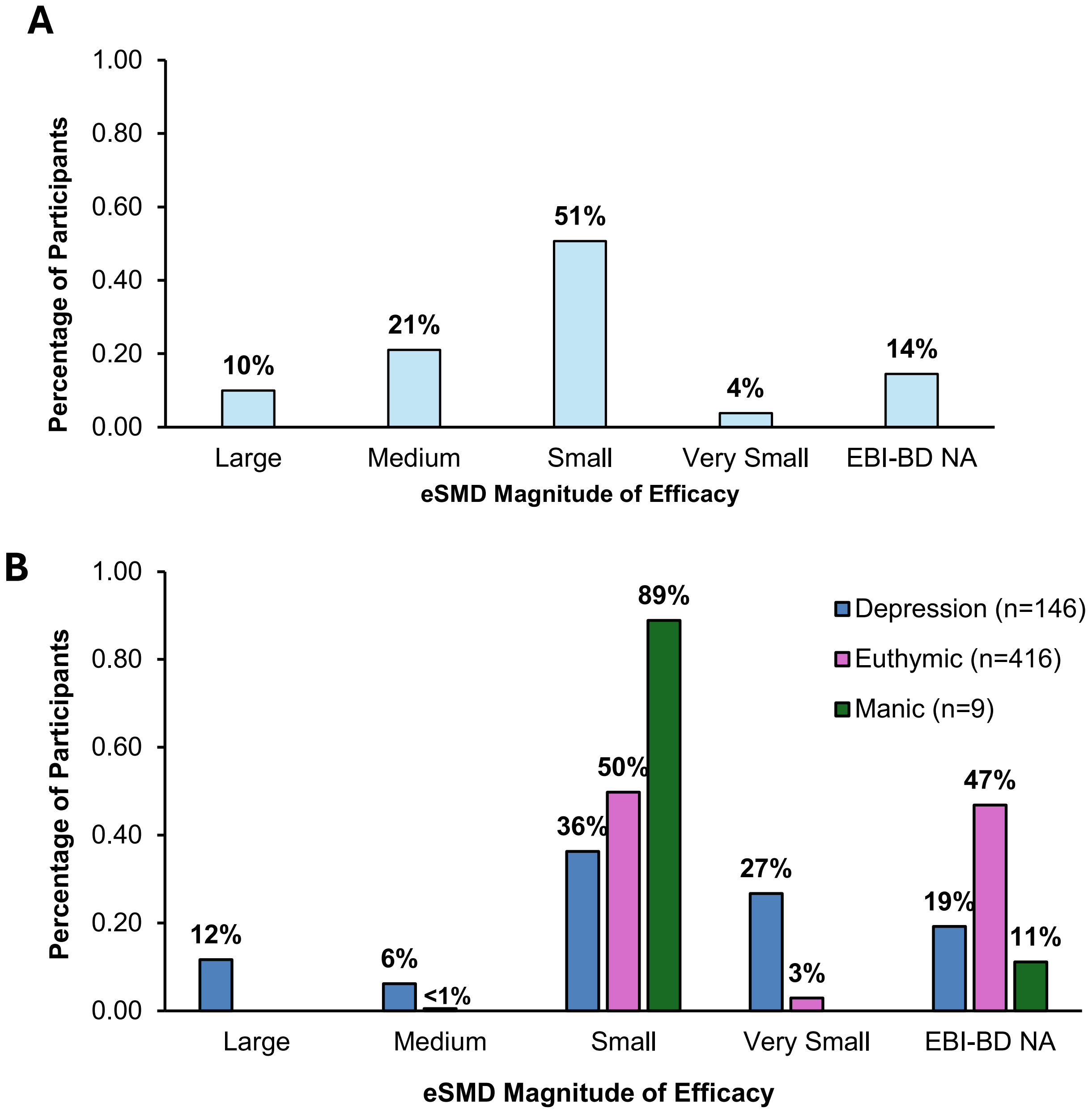



**Supplemental Figure 3.** Proportion of participants prescribed psychotropics with varying magnitude of meta-analytic efficacy based on eSMDs with moderate or high GRADE ratings. Magnitude defined based on hierarchy in the following order: Large > 0.8*, Medium 0.5-0.8, Small 0.2-0.49, Very Small <0.2, EBI-BD – NA indicates medication that is not available in the tool, has a low/very low GRADE rating, or a monotherapy with negative point estimates. **A)** Overall (n= 580); **B)** Stratified by current BD phase (n=571), dropped participants in a mixed phase (n=9).

BD = bipolar disorder; EBI-BD = Evidence-Based Interventions for Bipolar Disorder; eSMD = estimated standardized mean differences; GRADE = Grading of Recommendations Assessment, Development and Evaluation. *Note: Large effect sizes are rare in EBID-BD and not observed with the most established medications, low reporting of regimens with large effect sizes does not necessarily indicate poor treatment quality

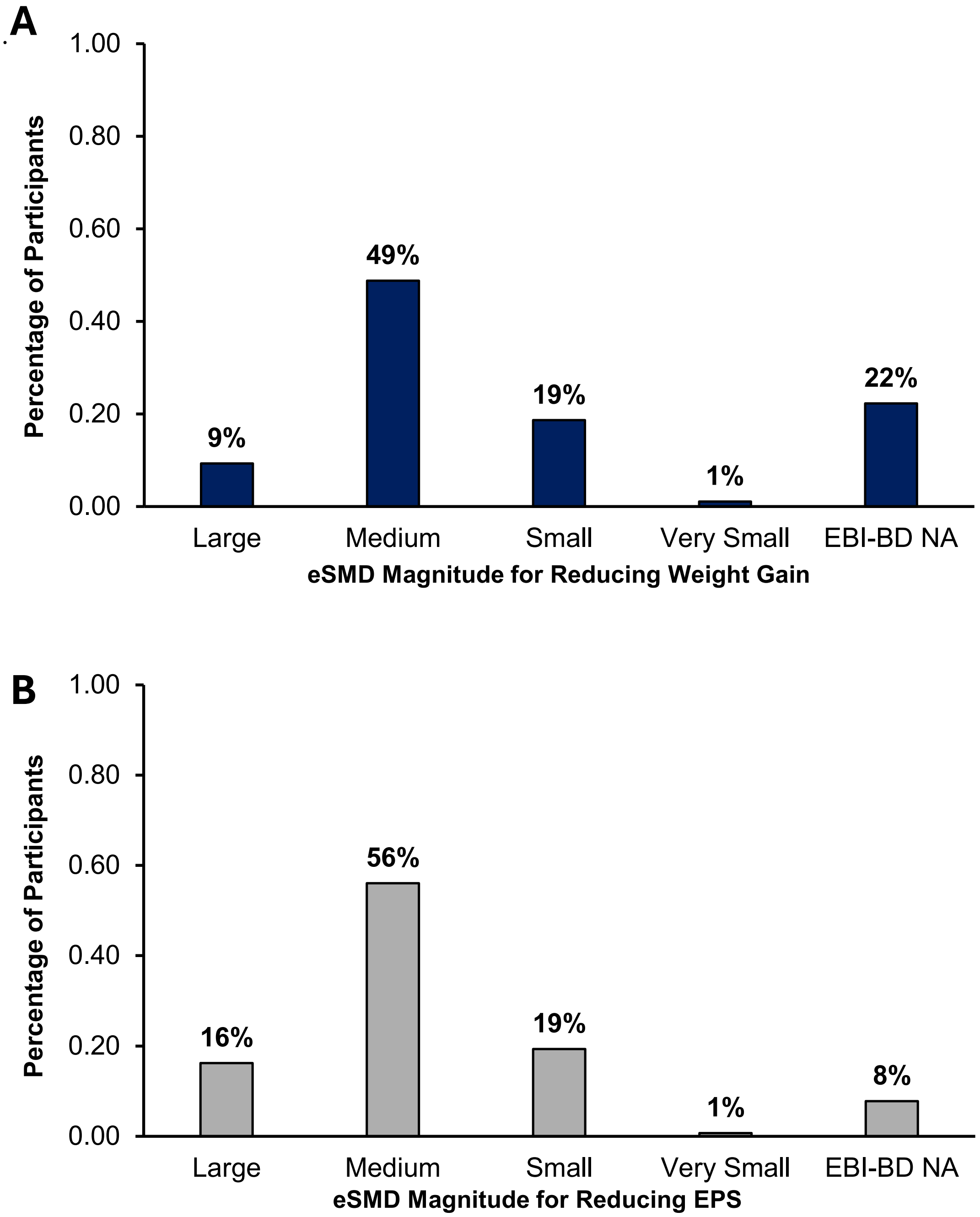


**Supplemental Figure 4.** Proportion of participants prescribed psychotropics with varying magnitude of meta-analytic based on eSMDs for all participants (n=580). Magnitude defined based on hierarchy in the following order: Large > 0.8*, Medium 0.5-0.8, Small 0.2-0.49, Very Small <0.2,EBI-BD – NA indicates medication that is not available in the tool, or a monotherapy with positive point estimates. **A)** Outcome: weight gain; **B)** Outcome: EPS

EBI-BD = Evidence-Based Interventions for Bipolar Disorder; EPS = extrapyramidal symptoms, eSMD = estimated standardized mean differences; NA = Not applicable. *Note: Large effect sizes are rare in EBID-BD and low reporting of regimens with large effect sizes does not necessarily indicate poor treatment quality

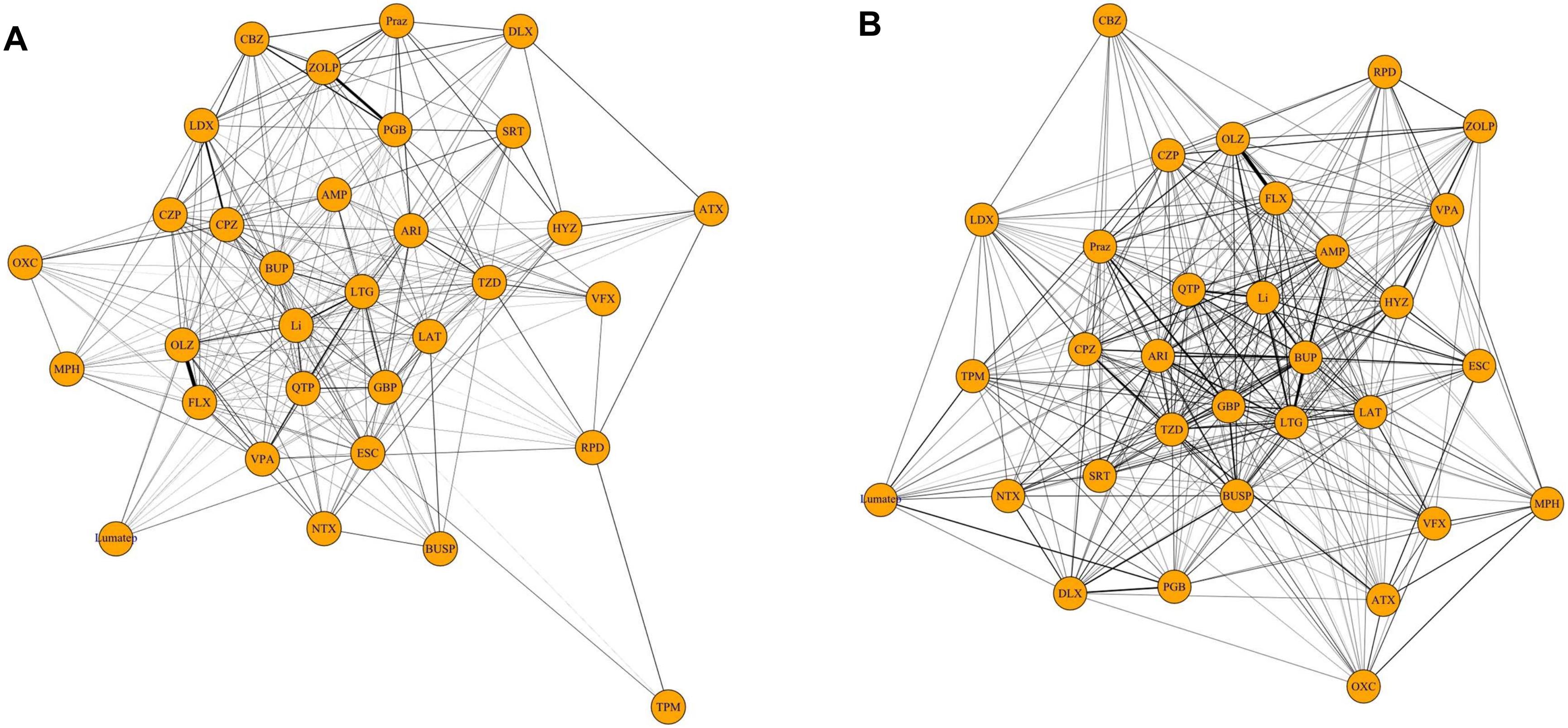


**Supplemental Figure 5. Co-prescribing network of psychotropics in the $BD^2$ cohort. Thicker edges correspond to more commonly co-prescribed medications.**

**A) Males. Ordered by strength centrality:** Lamotrigine (LTG), Olanzapine (OLZ), Cariprazine (CPZ), Lithium (Li), Pregabalin (PGB), Fluoxetine (FLX), Bupropion (BUP), Aripiprazole (ARI), Zolpidem (ZOLP),Gabapentin (GBP), Quetiapine (QTP), Clonazepam (CZP), Trazodone (TZD), Lisdexamfetamine (LDX), Prazosin (Praz), Escitalopram (ESC), Carbamazepine (CBZ), Lurasidone (LAT), Valproate/divalproex (VPA), Sertraline (SRT), Hydroxyzine (HYZ), Naltrexone (NTX), Amphetamine mixed salts (AMP), Duloxetine (DLX), Risperidone (RPD), Methylphenidate (MPH), Venlafaxine (VFX), Oxcarbazepine (OXC), Buspirone (BUSP), Atomoxetine (ATX), Lumateperone (Lumatep), Topiramate (TPM).

**B) Females. Ordered by strength centrality:** Lamotrigine (LTG), Bupropion (BUP), Gabapentin (GBP), Lithium (Li), Trazodone (TZD), Quetiapine (QTP), Buspirone (BUSP), Aripiprazole (ARI), Lurasidone (LAT), Amphetamine mixed salts (AMP), Fluoxetine (FLX), Prazosin (Praz), Olanzapine (OLZ), Cariprazine (CPZ), Hydroxyzine (HYZ), Clonazepam (CZP), Duloxetine (DLX), Sertraline (SRT), Escitalopram (ESC), Pregabalin (PGB), Topiramate (TPM), Valproate/divalproex (VPA), Venlafaxine (VFX), Naltrexone (NTX), Atomoxetine (ATX), Lisdexamfetamine (LDX), Zolpidem (ZOLP), Risperidone (RPD), Methylphenidate (MPH), Oxcarbazepine (OXC), Lumateperone (Lumatep), Carbamazepine (CBZ).
